# Working Conditions, Burnout and Intention to Leave the Midwifery Profession Among Midwives in the West Bank: A Cross-Sectional Study

**DOI:** 10.64898/2026.12.24.26371422

**Authors:** Saadeddine Sidani, Ibtesam Dwekat, Amaya Najma Razmi, Eatimad Abbas, Nadia Altaher, Reem Miqdadi, Mollie Fair, Hadeel Masri, Hannah Tappis, Shatha Elnakib

## Abstract

**Background:** Midwives serve as vital frontline providers of maternal and newborn care, especially in humanitarian settings where health systems are unstable and workforce shortages are widespread. Despite their crucial role in ensuring continuity of care, they often encounter significant political, professional and personal stressors that impact their retention.

**Objective:** This study aims to evaluate the experiences of early-career midwives in the West Bank, including levels of burnout and intention to leave the midwifery profession and its associated factors.

**Method:** A cross-sectional survey was conducted among early- and mid-career midwives in the West Bank, defined as those who had been practicing midwifery for 10 years or less. Ethical approval was obtained from the Johns Hopkins Bloomberg School of Public Health Institutional Review Board (IRB) and Al-Quds University. Data were collected between November and December 2025 using a self-administered online questionnaire. Descriptive statistics were used to summarize participant characteristics and key study variables. Bivariable and multivariable logistic regression analyses were performed to identify factors associated with intention to leave the midwifery profession.

**Results:** A total of 264 midwives participated in the study. Of these, 41.3% reported an intention to leave the midwifery profession before retirement, and approximately 70% of participants experienced moderate or high burnout. Conflict-related violence was widespread, with more than three-quarters of participants (76.9%) reporting that they work in facilities located in areas that are occasionally or frequently affected by security threats. Over one-quarter (27.3%) reported delays due to military checkpoints, 23.9% reported fear of road closures or violence during their commute, and 39.4% reported experiencing workplace violence. In unadjusted analyses, work-related burnout, job dissatisfaction, performing tasks outside the job description, and inability to safely commute during conflict were significantly associated with intention to leave. After adjustment, entering the profession because it was chosen by someone else (aOR: 2.99, 95% CI: 1.26-7.09), job dissatisfaction (aOR: 4.38, 95% CI: 1.42-13.50), performing tasks outside one’s job description (aOR: 2.21, 95% CI: 1.09-4.51), and inability to safely commute during conflict (aOR: 2.17, 95% CI: 1.00-4.74) remained independently associated with higher odds of intending to leave, whereas career advancement opportunities remained associated with lower odds (aOR: 0.40, 95% CI: 0.18-0.89).

**Conclusion:** The midwifery workforce in Palestine faces substantial challenges, including burnout, workplace violence, and attrition threats. Strengthening working conditions, professional support, staffing, career development, and protection from violence are key to sustaining the midwifery workforce and sustaining quality maternal and newborn care.

## Introduction

Midwives are essential health workers, and often the primary providers of maternal and newborn healthcare. When supported by an enabling environment, midwives can provide up to 90% of essential sexual, reproductive, maternal, newborn, child, and adolescent health (SRMNCAH) (WHO,2024). In humanitarian settings, where healthcare is disrupted and health workforce shortages are heightened, the role of midwives becomes even more critical. Yet, midwives working in these contexts often face formidable challenges that threaten their wellbeing and undermine their retention (Beek et al., 2019; Dey et al., 2024).

Health workers in conflict settings face compounded stressors that extend beyond occupational pressures. These include chronic exposure to mass casualties and traumatic injuries, resource scarcity, moral injury, and threats to personal safety (Elhadi et al., 2020). The psychological consequences are well-documented, including post-traumatic stress disorder, major depression, anxiety disorder, and functional disability (Murthy & Lakshminarayana, n.d.). Furthermore, health workers during conflicts experience both direct violence, such as attacks on health facilities, targeted killings, abductions, and assault, and structural violence, manifested through blockades, movement restrictions, and destruction of infrastructure like roads leading to health facilities (Rubenstein and Bittle, 2010). Midwives inhabit a difficult position within conflict-affected health systems. Because they are sometimes one of few if not the only skilled frontline providers, midwives play a pivotal role in sustaining the delivery of maternal and newborn care, while concurrently, being members of the same communities that are affected by conflict (citation). During crisis, midwives are often forced to expand their scope of work and responsibilities in reaction to human resource and supply shortages, and other disruptions (Orlando et al., 2025).

Burnout and experiences of violence have direct implications for workforce retention and sustainability in conflict settings. A growing body of evidence demonstrates that burnout is strongly associated with intention to leave the profession, particularly during times of crisis (Harry et al., 2022; L. Rotenstein et al., 2026; Sinsky et al., 2017). The resultant attrition can contribute to workforce shortages and the loss of trained personnel, placing additional pressure on those who remain and potentially further exacerbating burnout and compromising the quality of care. In conflict-affected settings, these consequences may be particularly severe because conflict can also disrupt health-worker education and training, limiting the health system’s capacity to replenish and sustain its workforce. (Onvlee et al., 2023).

The occupied West Bank provides a critical case for examining these dynamics. The territory is under Israeli military occupation, a defining feature of which has been movement restrictions, checkpoints, and illegal settlement expansion, with conditions that have dramatically worsened since October 2023, where genocide in Gaza has intensified military operations and have disrupted access to health services, health worker mobility, and supply chains (United Nations Population Fund, 2024; World Health Organization, 2025). Within this context, midwives operate within a health system characterized by significant structural and operational constraints and pervasive violence. Evidence from recent qualitative research indicates that maternity care providers frequently work under conditions of unsafe birthing conditions, chronic shortages of essential medical supplies, and severe staffing limitations (Madany et al., 2026). These challenges are further compounded by the broader political and security context in the occupied Palestinian territory. The Israeli government has also imposed a financial siege on the area, withholding Palestinian customs revenue which has left the health system underfunded and caused disruptions in salaries of health workers (*Israel’s Financial Stranglehold on the Occupied Palestinian Territory Must End: UN Experts*, 2025). Together, these intersecting health system constraints and political determinants create a challenging environment for midwifery practice and workforce retention

Despite the essential role of midwives in sustaining maternal and newborn health services in the occupied West Bank, there is limited research examining their working conditions, burnout levels, and factors affecting workforce retention. Understanding the experiences of early and mid-career midwives is particularly important, as formative career experiences often shape long term retention. With a marked escalation in conflict since October 2023, there is an urgent need for evidence to inform workforce support interventions. This study has two objectives: (1) to describe the employment conditions, workplace environment, conflict-related challenges, and prevalence and levels of burnout among early and mid-career midwives in the West Bank; and (2), identify factors associated with intention to leave the midwifery profession,

## Methods

### Study Design and Sampling Strategy

We conducted a cross-sectional survey among early- and mid-career midwives in the West Bank, Occupied Palestinian Territories, between November 22 and December 14, 2025. The target population included midwives who had graduated from a midwifery program within the preceding ten years and were currently practicing in governmental, non-governmental, United Nations Relief and Works Agency for Palestine Refugees in the Near East (UNRWA), or private health facilities in the West Bank. Midwives who were not currently practicing or were working outside the midwifery profession were excluded.

We employed a census-style non-probability recruitment strategy, attempting to reach all eligible midwives (total population sampling) using contact information provided by the Palestinian Nursing and Midwifery Association. Based on their records, approximately 500 midwives graduated within the past ten years and were currently working as midwives. Trained data collectors contacted potential participants by telephone to ascertain eligibility, introduce the study, and invite participation. Midwives who agreed to participate were sent a link to the online survey. A total of 550 midwives were contacted and screened for eligibility. Of these, 269 met the eligibility criteria and were invited to participate. Among eligible midwives, 264 completed the survey, yielding a response rate of 98.1%; five eligible participants did not complete the survey.

### Data Collection

The survey instrument was adapted from a questionnaire developed for the EQUAL Consortium midwifery study and tailored to the West Bank context by the study team (Tappis et al 2026). Content validity was assessed during a study inception workshop with local midwifery experts, who reviewed the items for relevance, clarity, and cultural appropriateness. The questionnaire was then translated into Arabic using a forward- and backward-translation process. The Arabic version was pilot tested with 21 midwives, of whom 16 completed the survey. Minor revisions to wording and response options were made based on participant feedback. Data collected during the pilot test were stored separately and were not included in the final analysis.

The final questionnaire was administered as an anonymous, self-administered online survey hosted on the KoboToolbox platform. Completion of the questionnaire required approximately 20–30 minutes.

### Variable Definition and Measurement

The survey **(Supplementary File 1)** consisted primarily of closed-ended questions, capturing information across five domains: (1) sociodemographic and professional characteristics, (2) employment and work characteristics, (3) workplace environment and occupational conditions, (4) conflict-related security factors, and (5) perceived workload, recognition, and job security.

Sociodemographic variables included age (continuous), marital status (engaged, married, single, widowed, divorced/separated), and governorate of employment (North, South, Center). Professional characteristics included reason for choosing midwifery as a profession (self-chosen, only available/affordable/accessible option, chosen or assigned by someone else), workplace location (rural, urban, camp), and years of professional experience (0–2, 3–6, >6 years).

Employment characteristics included working days per week, maximum daily patient load, daily staffing availability, overtime work, monthly salary payment timeliness, receipt of full salary, facility type (governmental, private, NGO, UNRWA), and primary workplace setting (hospital, primary healthcare/community, private/specialized).

Workplace environment measures included overall job satisfaction (satisfied, neither satisfied nor dissatisfied, dissatisfied), exposure to workplace violence (yes/no, based on self-report of any physical or verbal violence experienced at work), performing tasks outside one’s job description (yes/no), performing tasks without adequate training (yes/no), and feeling unprepared for workplace conditions (yes/no). Perceived workplace conditions, including workload pressure, recognition, and job security, were assessed using a Likert-scale instrument referred to as the Midwife Subjective Scale.

Conflict-related variables captured exposures specific to the occupation context, including whether the respondent’s facility was located in an area affected by security threats (rarely vs. occasionally/frequently), delays due to military checkpoints during commute (yes/no), inability to safely commute during periods of conflict (yes/no), and fear of road closures or violence during commute (yes/no).

Burnout was measured using the Copenhagen Burnout Inventory (CBI), a validated 19-item instrument designed to measure burnout across three domains: personal burnout (6 items), work-related burnout (7 items), and client-related burnout (6 items) *(Kristensen et al., 2005)*. Items were rated on a five-point Likert scale ranging from “always” to “never” or “to a very high degree” to “to a very low degree”. Responses were converted to a 0–100 scale, with higher scores indicating higher levels of burnout. Subscale scores were calculated as the mean of constituent items. Overall burnout was calculated as the mean of the three subscale scores. Consistent with established thresholds, scores were categorized as: no/low burnout (<50), moderate burnout (50–74), high burnout (75–99), and severe burnout (100) (Borritz, 2006).

Intention to leave the profession, our primary outcome of interest, was assessed using a direct question asking participants whether they were planning to leave the profession for purposes other than retirement. Responses were categorized as yes, no, or don’t know.

### Statistical Analysis

Descriptive statistics were used to summarize participants’ sociodemographic characteristics, employment conditions, workplace environment, burnout levels, and conflict-related experiences. Continuous variables were summarized using means and standard deviations (SD); categorical variables were summarized using frequencies and percentages.

The primary outcome was intention to leave the midwifery profession. Descriptive analyses included all response categories (yes/no/don’t know). For regression analyses, participants responding "don’t know" were excluded, and intention to leave was analyzed as a binary outcome (yes/no).

Bivariable logistic regression analyses were conducted to examine associations between potential predictors and intention to leave the profession. Potential predictors included sociodemographic and professional characteristics, employment conditions, workplace environment factors, conflict related challenges, perceived workplace conditions, and burnout. Associations were reported as odds ratios (ORs) with corresponding 95% confidence intervals.

Multivariable logistic regression analyses were conducted using a conceptual modeling approach. Variables were grouped into five domains: (1) sociodemographic and professional characteristics, (2) employment and work characteristics, (3) workplace environment and occupational conditions, (4) conflict related security factors, and (5) perceived workload, recognition, and job security. Separate multivariable models were developed for each domain.

The sociodemographic model (model 1) included all demographic and professional variables. Models examining employment, workplace, conflict related, and perceived workplace factors (models 2-5) were adjusted for three covariates retained based on theoretical relevance and findings from Model 1: age, reason for choosing midwifery as a profession, and workplace location. Adjusted associations were reported as adjusted odds ratios (aORs) with corresponding 95% confidence intervals. Model fit was assessed using Pearson goodness of fit tests. Statistical significance was evaluated at an alpha level of 0.05. All analyses were conducted using Stata version 15.1 (StataCorp, College Station, TX).

### Ethical Considerations

Ethical approval was obtained from the Johns Hopkins Bloomberg School of Public Health Institutional Review Board (IRB34141) and from Al-Quds University in Palestine with Ref NO: 598/REC/2025. All participants provided electronic informed consent prior to survey completion.

## Results

### Participant Characteristics

The study included 264 midwives. Table 1 presents sociodemographic and professional characteristics of participating midwives, stratified by their intention to leave midwifery. The mean age of participants was 27.6 years (SD = 3.3) and was comparable across those intending to leave and those intending to stay in the profession. More than half of participants were married (53.4%), while 37.1% were single. Most respondents reported having themselves chosen midwifery as a profession (70.5%), whereas 22% indicated that the profession was chosen for them by someone else and 7.6% reported selecting midwifery because it was the only available, affordable, or accessible option.

**Table 1:** Sociodemographic and Professional Characteristics of Midwives by Intention to Leave the Profession, West Bank, Palestine (N = 264)

| **Variable** | **Intention to Leave Midwifery** |  |  |  |
|  | **Total (N=264)** | **Yes (n=109)** | **No (n=87)** | **Don't know (n=68)** |
|  | **Mean ± SD or n (%)** | **Mean ± SD or n (%)** | **Mean ± SD or n (%)** | **Mean ± SD or n (%)** |
|---|---|---|---|---|
| **Age (years)** | 27.60 ± 3.28 | 27.29 ± 2.85 | 28.08 ± 3.62 | 27.49 ± 3.45 |
| **Marital status** |  |  |  |  |
| Engaged | 17 (6.44) | 8 (7.34) | 3 (3.45) | 6 (8.82) |
| Married | 141 (53.41) | 60 (55.05) | 49 (56.32) | 32 (47.06) |
| Single | 98 (37.12) | 39 (35.78) | 31 (35.63) | 28 (41.18) |
| Widowed | 1 (0.38) | 0 (0) | 1 (1.15) | 0 (0.00) |
| Divorced/separated | 7 (2.65) | 2 (1.83) | 3 (3.45) | 2 (2.94) |
| **Reason for choosing midwifery as a profession** |  |  |  |  |
| Self-chosen | 186 (70.45) | 67 (61.47) | 70 (80.46) | 49 (72.06) |
| Only available/affordable/accessible option | 20 (7.58) | 11 (10.09) | 4 (4.60) | 5 (7.35) |
| Chosen or assigned by someone else | 58 (21.97) | 31 (28.44) | 13 (14.94) | 14 (20.59) |
| **Governorate of employment (n=250)** |  |  |  |  |
| North | 81 (32.40) | 29 (28.71) | 34 (40.00) | 18 (28.13) |
| South | 114 (45.60) | 46 (45.54) | 34 (40.00) | 34 (53.13) |
| Center | 55 (22.00) | 26 (25.74) | 17 (20.00) | 12 (18.75) |
| **Workplace location** |  |  |  |  |
| Rural | 30 (11.36) | 10 (9.17) | 16 (18.39) | 4 (5.88) |
| Urban | 221 (83.71) | 99 (90.83) | 61 (70.11) | 61 (89.71) |
| Camp | 13 (4.92) | 0 (0) | 10 (11.49) | 3 (4.41) |
| **Professional experience (years)** |  |  |  |  |
| 0-2 years | 97 (36.74) | 39 (35.78) | 39 (44.83) | 19 (27.94) |
| 3-6 years | 114 (43.18) | 50 (45.87) | 27 (31.03) | 37 (54.41) |
| More than 6 years | 53 (20.08) | 20 (18.35) | 21 (24.14) | 12 (17.65) |

Values are presented as mean ± standard deviation (SD) or n (%). Percentages are column percentages. Sample sizes vary across variables because of missing responses.

Participants were employed across multiple governorates of the West Bank, with the largest proportion working in the South (45.6%), followed by the North (32.4%) and Center (22%). The majority worked in urban settings (83.7%), while 11.4% worked in rural areas and 4.9% in camps. Regarding professional experience, 43.2% had 3–6 years of experience, 36.7% had 0–2 years of experience, and 20.1% had more than six years of experience.

### Employment Conditions, Workplace Environment, and Experience of Conflict

Table 2 summarizes employment characteristics, workplace environment factors, and conflict-related security conditions among participating midwives, stratified by their intention to leave midwifery.

**Table 2:** Employment Characteristics, Workplace Environment, and Conflict-Related Security Factors Among Midwives by Intention to Leave the Profession, West Bank, Palestine (N = 264)

| **Variable** | **Intention to Leave Midwifery** |  |  |  |
|  | **Total (N=264)** | **Yes (n=109)** | **No (n=87)** | **Don't know (n=68)** |
|  | **Mean ± SD or n %** | **Mean ± SD or n %** | **Mean ± SD or n %** | **Mean ± SD or n %** |
|---|---|---|---|---|
| **Employment and Work Characteristics** |  |  |  |  |
| **Working days per week** | **4.75 ± 1.17** | **4.82 ± 1.09** | **4.59 ± 1.22** | **4.85 ± 1.23** |
| **Overtime work (n=250)** |  |  |  |  |
| No | 154 (61.60) | 64 (63.37) | 51 (60.00) | 39 (60.94) |
| Yes | 96 (38.40) | 37 (36.63) | 34 (40.00) | 25 (39.06) |
| **Monthly salary paid on time (n=250)** |  |  |  |  |
| No | 131 (52.40) | 60 (59.41) | 43 (50.59) | 28 (43.75) |
| Yes | 119 (47.60) | 41 (40.59) | 42 (49.41) | 36 (56.25) |
| **Works in a public facility (n=250)** |  |  |  |  |
| No | 172 (68.80) | 73 (72.28) | 51 (60.00) | 48 (75.00) |
| Yes | 78 (31.20) | 28 (27.72) | 34 (40.00) | 16 (25.00) |
| **Works in a private facility (n=250)** |  |  |  |  |
| No | 100 (40.00) | 36 (35.64) | 42 (49.41) | 22 (34.38) |
| Yes | 150 (60.00) | 65 (64.36) | 43 (50.59) | 42 (65.63) |
| **Works in an NGO facility (n=250)** |  |  |  |  |
| No | 239 (95.60) | 96 (95.05) | 82 (96.47) | 61 (95.31) |
| Yes | 11 (4.40) | 5 (4.95) | 3 (3.53) | 3 (4.69) |
| **Works in a UNRWA facility (n=250)** |  |  |  |  |
| No | 230 (92.00) | 95 (94.06) | 75 (88.24) | 60 (93.75) |
| Yes | 20 (8.00) | 6 (5.94) | 10 (11.76) | 4 (6.25) |
| **Primary facility type (n=242)** |  |  |  |  |
| Hospital | 167 (69.01) | 81 (81.00) | 44 (54.32) | 42 (68.85) |
| PHC/Community | 51 (21.07) | 11 (11.00) | 28 (34.57) | 12 (19.67) |
| Private/Specialized | 24 (9.92) | 8 (8.00) | 9 (11.11) | 7 (11.48) |
| **Work Environment and Occupational Conditions** |  |  |  |  |
| **Overall job satisfaction** |  |  |  |  |
| Satisfied | 131 (49.62) | 38 (34.86) | 56 (64.37) | 37 (54.41) |
| Neither satisfied nor dissatisfied | 92 (34.85) | 44 (40.37) | 23 (26.44) | 25 (36.76) |
| Dissatisfied | 41 (15.53) | 27 (24.77) | 8 (9.20) | 6 (8.82) |
| **Exposure to workplace violence** |  |  |  |  |
| No | 160 (60.61) | 60 (55.05) | 59 (67.82) | 41 (60.29) |
| Yes | 104 (39.39) | 49 (44.95) | 28 (32.18) | 27 (39.71) |
| **Performs tasks outside job description** |  |  |  |  |
| No | 129 (48.86) | 40 (36.70) | 54 (62.07) | 35 (51.47) |
| Yes | 135 (51.14) | 69 (63.30) | 33 (37.93) | 33 (48.53) |
| **Feels unprepared for workplace conditions** |  |  |  |  |
| No | 153 (57.95) | 56 (51.38) | 59 (67.82) | 38 (55.88) |
| Yes | 111 (42.05) | 53 (48.62) | 28 (32.18) | 30 (44.12) |
| **War Impact and Security Threats** |  |  |  |  |
| **Facility located in a high-risk security area** |  |  |  |  |
| No, rarely affected | 61 (23.11) | 24 (22.02) | 15 (17.24) | 22 (32.35) |
| Yes, occasionally/frequently affected | 203 (76.89) | 85 (77.98) | 72 (82.76) | 46 (67.65) |
| **Military checkpoint delays during commute** |  |  |  |  |
| No | 192 (72.73) | 70 (64.22) | 66 (75.86) | 56 (82.35) |
| Yes | 72 (27.27) | 39 (35.78) | 21 (24.14) | 12 (17.65) |
| **Unable to safely commute during conflict** |  |  |  |  |
| No | 197 (74.62) | 73 (66.97) | 71 (81.61) | 53 (77.94) |
| Yes | 67 (25.38) | 36 (33.03) | 16 (18.39) | 15 (22.06) |
| **Fear of road closures or violence during commute** |  |  |  |  |
| No | 201 (76.14) | 77 (70.64) | 72 (82.76) | 52 (76.47) |
| yes | 63 (23.86) | 32 (29.36) | 15 (17.24) | 16 (23.53) |

Values are presented as mean ± standard deviation (SD) or n (%). Percentages are column percentages. Sample sizes vary across variables because of missing responses. Respondents reporting “Don't know” regarding intention to leave were retained in descriptive analyses

Participants reported working an average of 4.8 ± 1.2 days per week, and 38.4% reported working overtime. Only 47.6% reported receiving their monthly salary on time.

Most respondents reported hospitals as their primary workplace (69%), followed by PHC/community settings (21.1%) and private or specialized facilities (9.9%). Regarding facility ownership, 68.8% worked in public facilities, 60% in private facilities, 4.4% in NGO facilities, and 8% in UNRWA facilities.

In terms of workplace environment and occupational conditions, approximately half of participants reported being satisfied with their job (49.6%), while 34.9% reported being neither satisfied nor dissatisfied and 15.5% reported dissatisfaction. More than half (51.1%) indicated that they performed tasks outside their job description, and 42.1% reported feeling unprepared for workplace conditions. Workplace violence was reported by 39.4% of respondents.

Conflict-related challenges were common among participants. More than three-quarters (76.9%) reported working in facilities located in areas that were occasionally or frequently affected by security threats. Over one-quarter (27.3%) reported that military checkpoints delayed their commute, while 25.4% indicated that they were unable to commute safely during periods of conflict. Additionally, 23.9% reported fear of road closures or violence during their commute.

### Burnout

Figure 2 presents the distribution of burnout levels across the CBI subscales. Burnout was highly prevalent: overall, over 70% of the sample reported moderate to severe burnout: 53.4% of participants experienced moderate burnout, 16.3% reported high burnout, and 1% reported severe burnout.

**Figure 1:**
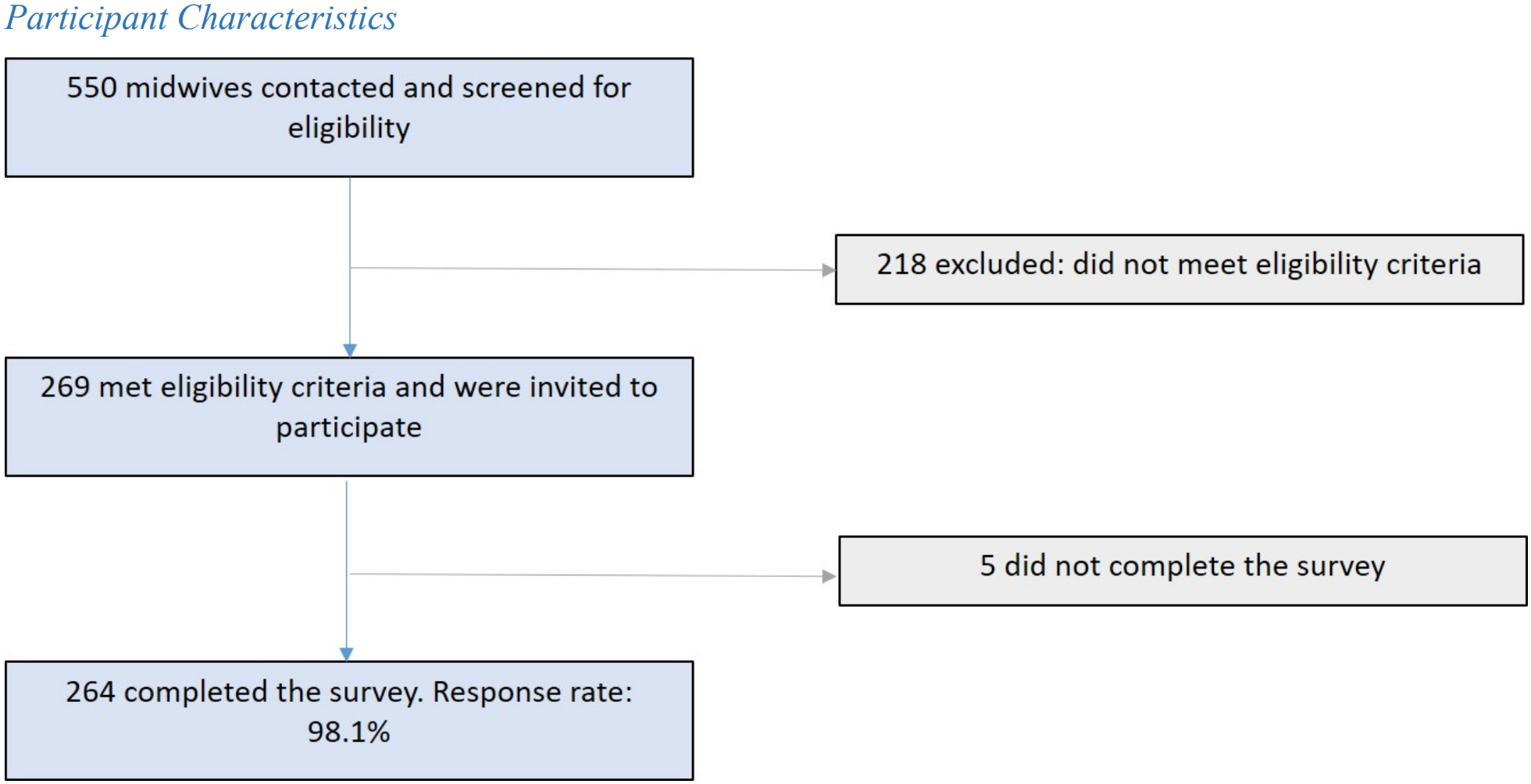
Flow diagram of participant screening, eligibility, and study participation.

**Figure 2:**
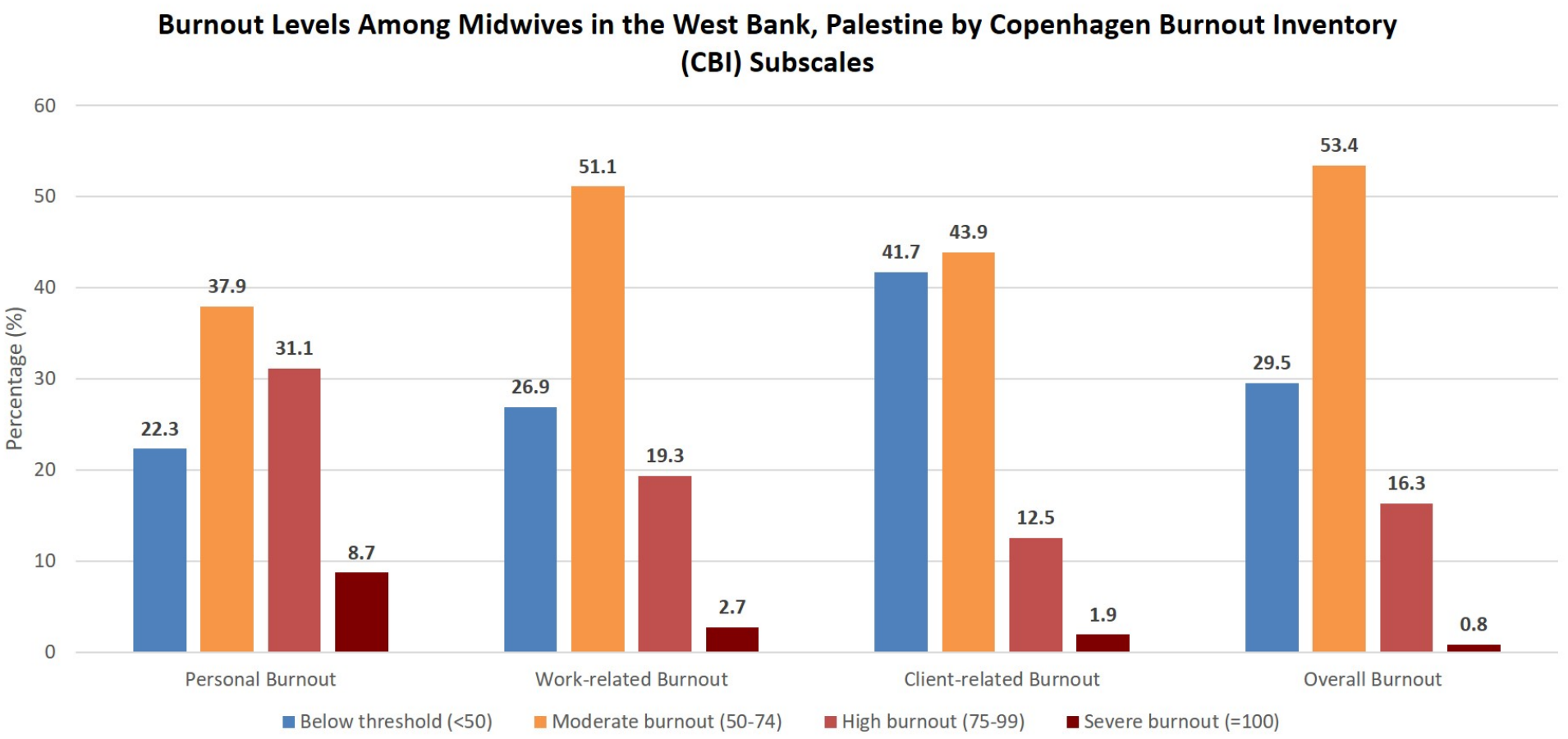
Distribution of Burnout Levels Among Early- and Mid-Career Midwives in the West Bank, Palestine, by Copenhagen Burnout Inventory Subscales (N = 264)

Burnout patterns varied across subscales. Work-related burnout highly prevalent, with 73.1% of participants scoring at or above the moderate threshold, including 51.1% with moderate burnout and 19.3% with high burnout. Personal burnout was also common, with 77.7% at or above moderate levels, including 31.1% reporting high personal burnout. Client-related burnout was comparatively lower, with 58.3% at or above moderate levels and 41.7% below the burnout threshold.

### Intention to Leave the Midwifery Profession

Among the 196 participants reporting a clear intention or leave or remain working in the midwifery profession, more than half (55.6%) intended to leave prior to retirement age.

Descriptively, midwives intending to leave differed from those intending to continue working until retirement in several ways (Tables 1 and 2). Those intending to leave appeared less likely to have self-selected midwifery as a career (61.5% vs. 80.5%) and more likely to report that the profession had been chosen or assigned by someone else (28.4% vs. 14.9%). They were more commonly employed in urban areas (90.8% vs. 70.1%), and in hospitals (81% vs 54.3%), and more frequently had three to six years of professional experience (45.9% vs. 31%). In contrast, participants with no intention to leave were more frequently employed in the North governorate (40% vs. 28.7%) and in camp settings (11.5% vs. 0%). Differences in age and marital status appeared less pronounced across intention-to-leave categories.

Participants intending to leave midwifery reported higher rates of job dissatisfaction (24.8 vs.9.2%), performing duties outside their job description (63.3% vs. 37.9%), exposure to workplace violence (45% vs. 32.2%), and feeling unprepared for workplace conditions (48.6% vs. 32.2%), They also reported greater challenges with military checkpoint delays during commuting (35.8% vs. 24.1%), inability to safely commute during conflict (33% vs. 18.4%), and fear of road closures or violence during commuting (29.4% vs. 17.2%).

Table 3 presents results from bivariable and multivariable logistic regression analyses examining factors associated with intention to leave the midwifery profession, including sociodemographic and professional characteristics (model 1), employment, and work characteristics (model 2), workplace environment and occupational conditions (model 3), conflict-related security factors (model 4), and perceived workload, recognition and job security (model 5).

**Table 3:** Unadjusted and Adjusted Odds Ratios for Factors Associated with Intention to Leave the Midwifery Profession, by Conceptual Domain, Among Midwives in the West Bank, Palestine

| **Variable** | **Unadjusted OR (95% CI)** | **p-value** | **Adjusted OR (95% CI)** | **p-value** |
|---|---|---|---|---|
| **Model 1: Sociodemographic and Professional Characteristics** |  |  |  |  |
| **Age (years)** | 0.93 (0.85–1.01) | 0.09 | 0.98 (0.86–1.12) | 0.76 |
| **Marital status** |  |  |  |  |
| Engaged (ref) | 1 | - | 1 | - |
| Married | 0.46 (0.12–1.82) | 0.27 | 0.59 (0.13–2.59) | 0.48 |
| Single | 0.47 (0.12–1.93) | 0.3 | 0.51 (0.11–2.33) | 0.39 |
| Widowed | 1 | - | 1 | - |
| Divorced/separated | 0.25 (0.03–2.32) | 0.22 | 0.26 (0.01–4.96) | 0.37 |
| **Reason for choosing midwifery as a profession** |  |  |  |  |
| Self-chosen (ref) | 1 | - | 1 | - |
| Only available/affordable/accessible option | 2.87 (0.87–9.47) | 0.08 | 2.21 (0.62–7.87) | 0.22 |
| Chosen or assigned by someone else | 2.49 (1.20–5.17) | 0.01 | 2.99 (1.26–7.09) | 0.01 |
| **Governorate of employment** |  |  |  |  |
| North (ref) | 1 | - | 1 | - |
| South | 1.59 (0.82–3.08) | 0.17 | 1.59 (0.73–3.44) | 0.24 |
| Center | 1.79 (0.82–3.94) | 0.15 | 2.29 (0.92–5.72) | 0.08 |
| **Workplace location** |  |  |  |  |
| Rural (ref) | 1 | - | 1 | - |
| Urban | 2.60 (1.11–6.09) | 0.03 | 2.63 (0.95–7.31) | 0.06 |
| Camp | 1 | - | 1 | - |
| **Professional experience (years)** |  |  |  |  |
| 0-2 years (ref) | 1 | - | 1 | - |
| 3-6 years | 1.85 (0.97–3.53) | 0.06 | 1.84 (0.88–3.85) | 0.11 |
| More than 6 years | 0.95 (0.45–2.03) | 0.9 | 0.97 (0.33–2.87) | 0.96 |
| **Model 2: Employment and Work Characteristics** |  |  |  |  |
| **Working days per week** | 1.19 (0.92–1.55) | 0.19 | 1.28 (0.91–1.79) | 0.16 |
| **Maximum daily patient load** | 0.99 (0.97–1.01) | 0.19 | 1.00 (0.97–1.02) | 0.90 |
| **Daily staffing availability** | 0.91 (0.80–1.04) | 0.16 | 0.79 (0.64–0.98) | 0.03 |
| **Monthly salary paid on time** |  |  |  |  |
| no (ref) | 1 | - | 1 | - |
| yes | 0.70 (0.39–1.25) | 0.23 | 0.97 (0.41–2.29) | 0.95 |
| **Receipt of full salary payment** |  |  |  |  |
| no (ref) | 1 | - | 1 | - |
| yes | 0.74 (0.41–1.32) | 0.3 | 0.59 (0.23–1.49) | 0.27 |
| **Works in a public facility** |  |  |  |  |
| no (ref) | 1 | - | 1 | - |
| yes | 0.58 (0.31–1.06) | 0.08 | 0.30 (0.08–1.10) | 0.07 |
| **Works in a private facility** |  |  |  |  |
| no (ref) | 1 | - | 1 | - |
| yes | 1.76 (0.98–3.18) | 0.06 | 0.60 (0.19–1.94) | 0.40 |
| **Primary facility type** |  |  |  |  |
| Hospital | 1 | - | 1 | - |
| PHC/Community | 0.21 (0.10–0.47) | <0.001 | 0.46 (0.17–1.29) | 0.14 |
| Private/Specialized | 0.48 (0.17–1.34) | 0.16 | 0.84 (0.23–3.08) | 0.79 |
| **Model 3: Workplace Environment and Occupational Conditions** |  |  |  |  |
| **Overall job satisfaction** |  |  |  |  |
| Satisfied (ref) | 1 | - | 1 | - |
| Neither satisfied nor dissatisfied | 2.82 (1.47–5.41) | 0.002 | 1.82 (0.88–3.77) | 0.11 |
| Not satisfied | 4.97 (2.04–12.11) | <0.001 | 4.38 (1.42–13.50) | 0.01 |
| **Work-related burnout severity** |  |  |  |  |
| No burnout (ref) | 1 | - | 1 | - |
| Moderate burnout | 2.64 (1.26–5.50) | 0.01 | 1.30 (0.55–3.05) | 0.55 |
| High burnout | 5.45 (2.15–13.79) | <0.001 | 1.82 (0.60–5.55) | 0.29 |
| Severe burnout | 1.93 (0.35–10.77) | 0.45 | 0.29 (0.03–2.66) | 0.27 |
| **Exposure to workplace violence** |  |  |  |  |
| no (ref) | 1 | - | 1 | - |
| yes | 1.72 (0.96–3.10) | 0.07 | 0.98 (0.47–2.04) | 0.96 |
| **Performs tasks outside job description** |  |  |  |  |
| no (ref) | 1 | - | 1 | - |
| yes | 2.82 (1.58–5.05) | <0.001 | 2.21 (1.09–4.51) | 0.03 |
| **Performs tasks without training** |  |  |  |  |
| no (ref) | 1 | - | 1 | - |
| yes | 1.64 (0.83–3.21) | 0.15 | 0.84 (0.35–1.97) | 0.68 |
| **Feels unprepared for workplace conditions** |  |  |  |  |
| no (ref) | 1 | - | 1 | - |
| yes | 1.99 (1.11–3.58) | 0.02 | 1.24 (0.62–2.46) | 0.55 |
| **Model 4: Conflict-related Security Factors** |  |  |  |  |
| **Facility located in a high-risk security area** |  |  |  |  |
| No, rarely affected (ref) | 1 | - |  |  |
| Yes, occasionally/frequently affected | 0.74 (0.36–1.51) | 0.41 | 0.53 (0.23–1.19) | 0.12 |
| **Unable to safely commute during conflict** |  |  |  |  |
| no (ref) | 1 | - |  |  |
| yes | 2.19 (1.12–4.29) | 0.02 | 2.17 (1.00–4.74) | 0.05 |
| **Fear of road closures or violence during commute** |  |  |  |  |
| no (ref) | 1 | - |  |  |
| yes | 1.99 (1.00–3.99) | 0.05 | 1.68 (0.75–3.77) | 0.21 |
| **Model 5: Perceived Workload, Recognition, and Job Security** |  |  |  |  |
| **Perceived job demands** |  |  |  |  |
| no (ref) | 1 | - | 1 | - |
| yes | 1.29 (0.43–3.85) | 0.65 | 0.67 (0.17–2.69) | 0.57 |
| neutral | 1.18 (0.32–4.42) | 0.8 | 1.00 (0.19–5.38) | 1.00 |
| **Adequate Work Promotions** |  |  |  |  |
| no (ref) | 1 | - | 1 | - |
| yes | 0.27 (0.13–0.54) | <0.001 | 0.40 (0.18–0.89) | 0.02 |
| neutral | 0.27 (0.13–0.55) | <0.001 | 0.37 (0.16–0.83) | 0.02 |
| **Perceived job insecurity** |  |  |  |  |
| no (ref) | 1 | - | 1 | - |
| Yes | 2.72 (1.35–5.49) | 0.005 | 2.01 (0.90–4.51) | 0.09 |
| Neutral | 1.16 (0.50–2.67) | 0.73 | 0.89 (0.34–2.32) | 0.81 |

Adjusted odds ratios (aORs) for Models 2–5 were estimated after controlling age, reason for choosing midwifery as a profession, and workplace location, which were retained as core adjustment variables.

In the first model, midwives who reported entering the profession because it was chosen or assigned by someone else had significantly higher odds of intending to leave compared with those who had self-selected the profession (aOR = 2.99, 95% CI: 1.26–7.09). No significant associations were observed for age, marital status, governorate, or years of professional experience.

In the second model, greater daily staffing availability was associated with lower odds of intending to leave (aOR = 0.79, 95% CI: 0.64–0.98). No significant associations were observed for working days per week, daily patient load, salary payment indicators, facility ownership, or primary facility type after adjustment.

In the third model, job dissatisfaction emerged as one of the strongest predictors of intention to leave. Midwives who reported dissatisfaction with their jobs had over four times the odds of intending to leave the profession compared with those who were satisfied (aOR = 4.38, 95% CI: 1.42–13.50). Performing tasks outside one’s job description was also independently associated with intention to leave (aOR = 2.21, 95% CI: 1.09–4.51). Although work-related burnout was associated with intention to leave in unadjusted analyses, these associations were no longer statistically significant after adjustment for workplace factors and the core adjustment variables.

In the fourth model, midwives who reported being unable to safely commute during periods of conflict had more than twice the odds of intending to leave the profession compared with those who did not report such difficulties (aOR = 2.17, 95% CI: 1.00–4.74). Other conflict-related indicators were not independently associated with the outcome after adjustment.

In the fifth model, perceived opportunities for career advancement were associated with lower odds of intending to leave. Compared with participants who perceived inadequate promotion opportunities, both those reporting adequate opportunities (aOR = 0.40, 95% CI: 0.18–0.89) and those expressing a neutral perception (aOR = 0.37, 95% CI: 0.16–0.83) had lower odds of intending to leave the profession. Perceived workload and job insecurity were not independently associated with the intention to leave after adjustment.

## Discussion

This study provides timely evidence on the working conditions, burnout levels, and workforce retention challenges facing early- and mid-career midwives in the occupied West Bank. Our findings reveal a workforce under substantial strain: more than 70% of participants reported moderate-to-severe burnout, and over 40% reported intending to leave the profession before retirement. This is perhaps unsurprising when interpreted against a backdrop of pervasive violence, political volatility, and frequent salary interruptions. Nonetheless, the findings demand urgent attention and action to protect this essential workforce and sustain maternal and newborn health services.

### Midwife burnout

Approximately 70% of midwives in our sample reported some form of burnout, indicating a substantial occupational burden. A scoping review of 27 studies examining work-related burnout among midwives reported the highest median scores of 48.4 and 46.4, compared with a median work-related burnout score of 57.1 in our study which is substantially higher (Sidhu et al., 2020). Our findings are also consistent with recent evidence from Palestine. Ahmead et al. (2024), in a study of 713 health professionals in the West Bank and Jerusalem, reported a burnout prevalence of 72.9%, similar to that observed in our sample. Similarly, Ahmad et al. (2025) found substantial occupational burnout among 141 critical-care health workers in Palestine, with 59.0% reporting high occupational exhaustion, 55.0% high depersonalization or loss of empathy, and 58.0% low personal accomplishment. Together, these findings suggest that the high burden of burnout observed among Palestinian midwives may reflect broader occupational pressures affecting the healthcare workforce.

Interventions to address burnout are therefore warranted. Evidence from a systematic review of 118 interventions targeting healthcare workers indicates that mental-health interventions can improve stress, emotional exhaustion, burnout, anxiety, and depression (Anger et al., 2024). For midwives working in the occupied West Bank, these approaches could include accessible mental health and psychosocial support, peer support, constructive clinical supervision, and workplace measures that promote wellbeing and resilience. Importantly, interventions should extend beyond individual coping strategies to address organizational and structural determinants of burnout, including workload, staffing, workplace support, and recognition.

Interestingly, the strong association observed between work-related burnout and intention to leave in the unadjusted analysis was attenuated after adjustment for workplace and career-related factors. This pattern may suggest that burnout is partly influenced by underlying working conditions and that interventions addressing staffing levels, workload distribution, and organizational support may be more effective than strategies focusing solely on burnout symptoms.

### Job satisfaction and intention to leave the midwifery profession

Nearly half of participants reported being satisfied with their job, a finding that may appear paradoxical given the high burnout prevalence and challenging working conditions. However, several factors may explain this pattern. First, in fragile and resource-constrained settings like Palestine, job satisfaction often reflects relative perceptions shaped by financial security, employment scarcity, and survival considerations rather than optimal working conditions (citation). Individuals may report satisfaction from having more consistent or secure employment than others in their communities. Second, job satisfaction theory conceptualizes satisfaction as multidimensional and influenced by both intrinsic and extrinsic factors (Herzberg, 1968). Service oriented professions often generate intrinsic satisfaction through meaningful client relationships and contribution to community wellbeing; research documents strong connections between job satisfaction and alignment with organizational mission (Locke, 1976); the responsibilities inherent in midwifery, including direct accountability for patient outcomes and the trust placed in providers by women and families, may drive intrinsic motivation and sustain professional commitment. Third, Islamic cultural values may also shape how individuals view their circumstances, thereby elevating their satisfaction independent of objective conditions. It is believed hardship should be tolerated virtues of patience (sabr) and reliance on God (Crowther et al., 2016; Hunter, 2004; Joshanloo, 2013).

Evidence from other low- and middle-income countries supports the coexistence of job satisfaction with burnout and turnover intention when employment stability provides relative security despite poor working environments (Franco et al., 2002; Willis-Shattuck et al., 2008). These dynamics underscore that job satisfaction alone is an insufficient indicator of workforce wellbeing.

Performing tasks outside one’s job description was also associated with intention to leave. More than half of participants reported this, reflecting the expanded scope of practice often required of health workers in humanitarian and resource-constrained settings (Orlando et al., 2025; Beek et al., 2019). Notably, more than one-third of participants reported feeling unprepared for workplace conditions, suggesting gaps between training and practice realities. Midwifery education in the West Bank has undergone significant reform: historically, training consisted primarily of ad hoc apprenticeships and short diploma programs lasting six months to two years. Since 1997, the Palestinian Ministry of Health has required midwives to complete a four-year bachelor’s degree aligned with International Confederation of Midwives (ICM) standards (Hassan et al., 2025). Despite these advances, evaluations of Palestinian midwifery curricula reveal gaps in specialized training, particularly in neonatology and high-risk obstetric care (Aqtam et al., 2024).

### Structural and conflict-related stressors

Our study also draws attention to the pervasive violence that midwives in Palestine face and its impact on their intention to continue practicing midwifery. Like other residents of the West Bank, midwives are exposed to the pervasive violence of Israel’s military occupation. Yet, they also face a dual burden in their capacity as health workers as they experience violence during their commute to work, at military checkpoints, and in the course of providing care (OCHA, 2024).The ubiquity of violence reported by participants in our study aligns with findings from other studies conducted in the West Bank, including a recent study of nurses, in which more than half of participants reported passing through military checkpoints to reach work (Farajalla, 2025).

Although attacks on health workers are prohibited under international humanitarian law, such attacks remain commonplace in conflict settings, particularly in Palestine (Usmany et al., 2025). The obstruction of health worker movement through checkpoints, road closures, and security barriers represents a form of structural violence that remains under-recognized despite its profound implications for workforce sustainability and health system functioning. While direct attacks on health facilities receive considerable international attention, the everyday impediments to health worker mobility may cumulatively exert equal or greater influence on workforce retention.

### Implications for policy and practice

Our findings point to several actionable strategies for supporting midwife retention in the occupied West Bank and similar conflict-affected settings.

First, the pervasiveness of reported mobility restrictions demands urgent and immediate advocacy and action to support the free, unimpeded, and safe movement of health workers in the West Bank. As enshrined in international humanitarian law, health personnel, ambulances, and patients should be protected and allowed to move without checkpoint delays, searches, or fear of violence. Our study documents important violations of these protections (Rubenstein & Bittle, 2010).

Second, workplace policies addressing violence and harassment, including violence from Israeli occupation forces, are needed, in addition to clear mechanisms for accountability. Facility-level protocols for documenting violence experienced by health workers not only at the facility but on the way to work, are needed to capture the full range of violence experienced by midwives and other health workers. Moreover, preparedness measures and considering accommodation during severe escalation could improve safety and mitigate stress.

Third, given the high prevalence of salary payment disruptions in our sample and the broader fiscal constraints affecting the Palestinian health system, ensuring timely and continuous remuneration for public-sector health workers remains an important workforce priority.

Finally, addressing turnover requires comprehensive retention strategies that improve working conditions, strengthen professional recognition, enhance opportunities for career advancement, and ensure greater employment stability for midwives. In particular, health workforce solutions, such as implementing task shifting and task sharing, could reduce burnout (Moran et al., 2023; Singh et al., 2021). Additionally, the State of the World’s Midwifery Report 2021 identified key elements to improving the midwifery workforce, including professional development, supervision, and mentorship (Bharj et al., 2016). Targeted interventions to provide emotional support via peer support groups of stress management resources, ensure equitable recognition, and address workload disparities can also improve sustainability (Andina-Diaz et al., 2025; Dent et al., 2024).

## Strength and limitations

Our study has several strengths. We achieved a high response rate (>90%), which reduces the potential for non-response bias and strengthens the representativeness of the study sample.

Moreover, we obtained responses from midwives across the West Bank, allowing us to capture experiences across diverse geographic settings. Finally, our study provides important evidence on burnout, workplace conditions, and intention to leave among midwives practicing in the context of ongoing conflict

Nevertheless, our findings should be interpreted in light of several limitations. First, we employed a cross-sectional design and measured intention to leave rather than actual attrition; therefore, we could not determine whether participants’ intentions ultimately translated into leaving the midwifery profession. Longitudinal follow-up would be necessary to quantify actual attrition and assess the effectiveness of retention interventions. Second, we relied on participants’ self-reports, and the findings may therefore be affected by social desirability bias or underreporting of certain experiences, such as workplace violence, due to concerns about potential consequences. However, the anonymous nature of the survey may have reduced this potential bias. Third, approximately one-quarter of participants responded “don’t know” when asked about their intention to leave the midwifery profession. Although these responses were retained in the descriptive analyses, they were excluded from the regression analyses because intention to leave was modeled as a binary outcome (yes/no). This reduced the analytic sample and may have affected the precision of the estimates or introduced bias if participants who were uncertain about leaving differed systematically from those who provided a definitive response. In addition, some current employment-related variables had missing observations because participants who reported not currently working in a health facility did not complete the current-job section of the survey. Consequently, sample sizes varied across some analyses.

## Conclusion

The midwifery workforce in Palestine remains dedicated to delivering maternal and newborn care despite difficult and resource-constrained conditions. However, the levels of burnout, intention to leave the profession, workplace violence, and systemic constraints identified in this study raise important concerns about workforce sustainability and the continuity of essential health services. Strengthening the midwifery workforce requires action across the education and employment continuum, including clearer career guidance and informed choice before entry into midwifery education, strengthened professional identity and mentorship during and after education, continuing professional development and supportive supervision, adequate staffing, and improved working conditions. Addressing these factors may support midwives’ wellbeing, preparedness, and longer-term retention.

## List of abbreviations

Adjusted odds ratio: (aOR)
Copenhagen Burnout Inventory: (CBI)
Confidence interval: (CI)
International Confederation of Midwives: (ICM)
Israeli new shekel: (ILS)
Institutional Review Board: (IRB)
Non-governmental organization: (NGO)
Odds ratio: (OR)
Primary healthcare: (PHC)
Standard deviation: (SD)
Sexual, reproductive, maternal, newborn, child, and adolescent health (SRMNCAH) United Nations Population Fund: (UNFPA)
United Nations Relief and Works Agency for Palestine Refugees in the Near East: (UNRWA)

## Declarations

### Ethics approval and consent to participate

Ethical approval was obtained from the Johns Hopkins Bloomberg School of Public Health Institutional Review Board (IRB34141) and from Al-Quds University (598/REC/2025). All participants provided electronic informed consent prior to survey completion.

### Consent for publication

Not applicable

### Availability of data and materials

The de-identified dataset will be posted on Figshare.

### Authors’ contributions

MF and SE conceptualized the study. ID, HM, EA and RM supported study implementation and coordinated data collection. SS, AR and NA conducted the data analysis. SS, EA and SE led manuscript writing. All authors have contributed to interpretation of the data, manuscript writing, and have read and approved the final version of the manuscript.

## Data Availability

Data will be posted on Figshare

## Acknowledgements

We would like to acknowledge the data collection team, the Palestinian Nursing and Midwifery Association, and the midwives who participated in the study.

